# Zambezi ECHO v1: A Shona–English Code-Switched Speech Benchmarking Dataset for Maternal, Reproductive, and Child Health Voice Applications

**DOI:** 10.64898/2026.12.05.26369733

**Authors:** T.F. Munzwa, T.K. Munzwa, K. Mwedzi

## Abstract

Many African patients do not speak to healthcare providers in a single language: they mix local languages with English, use English medical terms, or localize English words. Voice-enabled health tools must handle this, yet existing African speech benchmarks focus on accented English, read speech or general-domain recordings, not everyday patient queries. We introduce Zambezi ECHO v1, 965 scenario-elicited patient voice queries (∼5.12 hours) on maternal, sexual and reproductive, and child health, recorded by 31 speakers on their own phones across Zimbabwe. Most self-reported one of three regional Shona accents, with language profiles from Shona-dominant to English-dominant. Bilingual annotators transcribed each clip verbatim and tagged English, medical-terminology, and Shona-ised English spans. Three-quarters of clips contain at least one English span and 38% contain medical terminology. We benchmark four systems (Mansa, MMS, Khaya, and Sahara) on speech-to-text (STT) and, via loopback, text-to-speech (TTS) intelligibility. All four reach STT word error rates (WER) of 53– 55%, but character error rates (CER) range from 16.8% (MMS) to 24.8% (Sahara), and TTS loopback separates the systems clearly (WER 30.8-54.4%). Zambezi ECHO v1 is released under a CC BY-SA 4.0 licence. Access on Hugging Face is gated to protect contributors and to keep the data out of training sets.

## I. Introduction

Maternal and child health remains a major challenge in low- and middle-income countries (LMICs), where digital health tools can widen access to clinically validated information [1]. With the highest burden of maternal deaths and the most severe shortages of nurses and midwives [2], LMICs stand to benefit from always-available conversational agents, which in perinatal care have shown positive effects on knowledge, behaviours, attitudes, and service use [3], and a multilingual conversational framework has been proposed for maternal and child healthcare in Zimbabwe [4]. In Zimbabwe, the maternal mortality ratio fell from 657 to 217 deaths per 100,000 live births between 2007/2008 and 2018/2019 [5], still well above the global SDG 3.1 target of fewer than 70 per 100,000 live births by 2030, and evidence on voice-enabled tools performance for Zimbabwean patients remains thin [6].

Voice interfaces suit these settings because limited text literacy and high language diversity favour speaking over typing [7]. Yet speech recognition for African healthcare has been benchmarked mainly on African-accented English [8, 10], while many patients mix a local language with English. In Zimbabwe, where most people speak Shona as a first language [9], Shona–English code-switching is part of everyday conversation especially in healthcare settings.

Common Voice [11] and Meta’s MMS models [12] include Shona, but only as read speech. AfriSwitch [14] contains code-switched broadcast audio, and AfriSwitchCare [13] offers simulated medical consultations across eight languages, but both lack patient query focus or exclude Shona.

Zambezi ECHO v1 addresses this gap with a Shona-focused, code-switching-aware benchmark of short patient queries on maternal, sexual-reproductive, and child health. We describe its collection and annotation, report dataset statistics, and baseline speech-to-text (STT) and text-to-speech (TTS) results for four systems.

## II. Materials and methods

### A. Speakers and recording

Thirty-one speakers (aged 19–47, mean 28.3) recorded 965 unscripted audio queries using personal smartphones across Zimbabwe. Prompts covered 30 shared maternal, sexual-reproductive, and child health scenarios, plus one open query. Accent and language profiles were self-reported (Table 1). Audio was recorded as Opus and converted to MP3 without trimming or noise removal

**Table 1.**
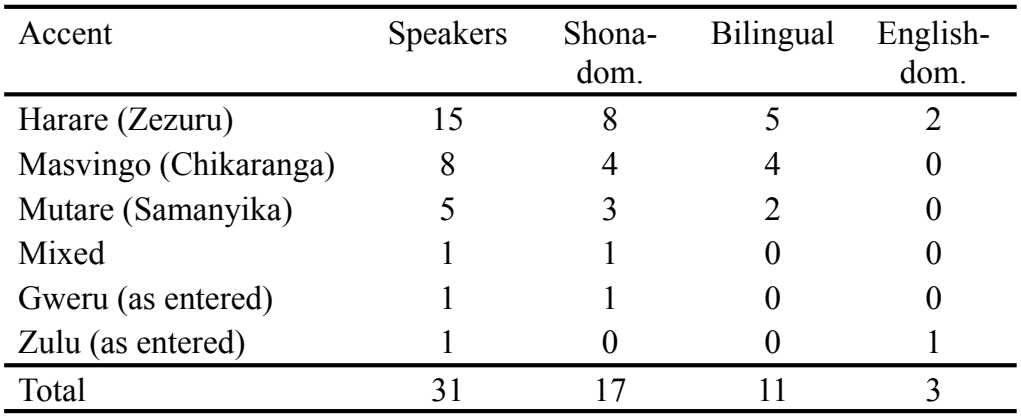
Speaker composition by accent and language-dominance profile.

### B. Prompts and collection

Speakers received 30 shared scenario prompts on common maternal, sexual-reproductive, and child-health situations (e.g. pregnancy symptoms, danger signs, a child’s fever, cervical cancer screening) and voiced a natural patient query for each, mixing Shona and English as they naturally would in clinics. For these 30 prompts, speakers role-played rather than describing their own conditions; a final open prompt invited them to ask any other health question of their own. Most completed this 31-prompt set; three (P-002, P-004, P-015) recorded a few extra prompts, giving 965 clips in total.

### C. Annotation

Bilingual (Shona–English) annotators worked in Label Studio in two passes, first marking Speech and Noise regions, then transcribing each speech region verbatim with inline tags for English spans ([EN]), medical terminology in either language ([MED], nested inside [EN] when spoken in English) and Shona-ised English, i.e. English stems with Shona morphology such as *screeniwa* (‘be screened’, from English ‘screen’) ([SHR]). Shona-lised English has no standard spelling, so annotators followed their own conventions. An AI assistant (Claude, Anthropic) was then used to flag possible transcription errors and omissions for the annotators to review. Region transcriptions were linked per clip and converted to the double-bracket tags of AfriSwitchCare [13] ([EN], [MED]) for reuse with existing tooling. Each clip is released with plain (untagged) and tagged transcriptions and with self-reported speaker and session metadata: age, location, accent, language profile, phone type, recording environment, noise level, health literacy, consent status and timestamp.

Inter annotation agreement was on 100 clips (10.4% of total dataset): 50 for the annotator 1–2 pair and 25 for each pair involving annotator 3. Cohen’s κ was computed over aligned words, CMI agreement with ICC(A,1), and 95% confidence intervals with a bootstrap. Transcription agreement was high and consistent across pairs (CER 6.5–8.0%; pooled 7.1%, about 92.9% agreement). English tags (κ 0.84–0.96; pooled 0.90) and CMI (ICC 0.92–0.96; pooled 0.94) were also reliable for every pair. Agreement was lower and varied more between pairs for medical-term (κ ≈ 0–0.53; pooled 0.27) and Shona-ised English tags (κ 0.08–0.57; pooled 0.20).

### D. Code-mixing statistics

For each tagged transcription we compute an approximate Code-Mixing Index (CMI) following Das and Gambäck [15, 16]. Let *n*_en_ be the number of words inside English-tagged spans, *n*_sn_ the number of words outside them and *n* = *n*_en_ + *n*_sn_. Then, for n > 0,

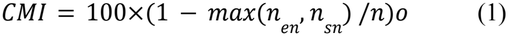

We also count switch points, the number of alternations between tagged and untagged spans within a clip, which approximates the alternation points of Gambäck and Das [16]. No tokens are treated as language-independent, so with two languages CMI runs from 0 (a clip entirely in Shona or entirely in English) to 50 (equal word counts in both). Both statistics come from tag boundaries rather than validated word-level language identification, so we treat them as indicative within this corpus.

### E. Baseline evaluation

We benchmarked four speech systems on all 965 clips: Mansa (African Languages Lab’s hosted API), MMS (Meta’s Massively Multilingual Speech models [12]), run locally on a T4 GPU using facebook/mms-1b-all with the Shona adapter for STT and facebook/mms-tts-sna for TTS; and Khaya (Khaya AI, formerly GhanaNLP), whose hosted API supports Shona (ISO 639-3: sna) for both tasks; and Sahara (Intron’s hosted speech API [20], which also supports Shona for both tasks. STT used Shona-specific settings across systems, while TTS used female voices for Mansa, Sahara, Khaya and MMS’s single Shona voice.

STT transcripts were compared with reference transcriptions; for TTS loopback evaluation, synthesized audio was transcribed by the corresponding system and compared with the reference. This approximates intelligibility, combining TTS and STT errors; it does not measure prosody or accent similarity. We calculated corpus-level WER and CER using jiwer, following text normalization with whisper_normalizer’s BasicTextNormalizer, consistent with Intron Health’s Intron-Multimodal-Benchmarking suite [17]. Diacritics were removed during normalization. For each clip we also flagged segment loss (more than 50% of reference words deleted), hallucination (inserted words exceeding 50% of the reference word count) and empty outputs. Hosted APIs were accessed in November 2026. Because clips are nested within speakers, we compared systems at the speaker level: for each speaker we identified the system with the lowest WER and CER, then tested these counts against equal performance (chi-square goodness-of-fit test) or, for a single system, against a chance rate of 1/4 (exact binomial test).

## III. Results

### A. Dataset statistics

The dataset contains 965 clips (about 5.12 hours) from 31 speakers from across Zimbabwe. The 936 clips with a recorded duration average 19.2 s (range 7.7–101.0 s), with about 28 words per clip. Overall, 726 clips (75%) contain at least one English span, 367 (38%) contain medical terminology and 96 (10%) contain Shona-ised English. 220 clips (23%) have no English-origin tag of any kind, and the remaining 19 contain Shona-ised English but no [EN] span. Clip-level CMI ranges from 0 to 50 (mean 13.3), and clips contain 4.3 switch points on average. Mean CMI per speaker ranges from 0.1 (P-031) to 34.0 (P-002), so the corpus covers a wide range of mixing rather than a single level.

### B. Speech-to-text results

WER differs by only 1.1 percentage points (53.4–54.5%; Table 2), yet the number of speakers for whom each system is best departs from equal performance (Sahara 18, Khaya 7, Mansa 5, MMS 1; χ^2^(3) = 20.48, p < 0.001). Sahara is best for 18 of 31 speakers (exact binomial test against a chance rate of 1/4, p < 0.001), but large losses on four English-heavy speakers (P-006, P-007, P-009, P-020; 72.9–85.1%) hold its corpus WER back. Excluding them, Sahara has the lowest WER (50.2% vs. 53.7–56.1%). CER separates the systems: MMS is lowest (16.8%; Mansa 18.1%, Khaya 21.1%, Sahara 24.8%) and best for 25 speakers (exact binomial test against a chance rate of 1/4, p < 0.001), so most of its errors are near misses.. Higher CER partly reflects lost speech: Sahara returned under half of the reference words in 71 clips (7.4%), 63 of them from four English-heavy speakers (P-006, P-007, P-009, P-020), and Khaya in 27 (2.8%), against two for MMS and one for Mansa. Only Khaya hallucinated (3 clips), and no system returned an empty transcript. Per-speaker WER ranges from 17.8% to 85.1%. The same speakers are hardest for Mansa, MMS and Khaya, while Sahara’s hardest are the English-heavy P-006 (85.1%), P-020 (81.8%) and P-009 (78.1%). Khaya is better on two English-heavy speakers, P-006 (19.8% vs. 36.2–85.1%) and P-009 (52.0% vs. 71.6– 78.1%). WER varies little by language profile (50.9–58.9%), but under the fixed Shona setting, English-dominant speakers (n = 3) have the highest CER for every system (19.1–28.9%).

**Table 2.** Speech-to-text results on the full release (965 clips, 31 speakers)

| System | WER (%) | CER (%) | Seg. loss (clips) | Median latency (s) |
|---|---|---|---|---|
| Mansa | 53.5 | 18.1 | 1 | 7.78 |
| MMS | 54.5 | 16.8 | 2 | 0.61† |
| Sahara | 55.0 | 24.8 | 71 | 10.28 |
| Khaya | 53.4 | 21.1 | 27 | 31.96* |

†Run locally on a T4 GPU; Mansa, Sahara and Khaya are hosted APIs, so latencies reflect deployment speeds. \*Includes the benchmark script’s rate-limit waits and resends.

### C. Text-to-speech loopback results

TTS loopback separates the systems far more clearly than STT (Table 3): Khaya reaches 30.8% WER, against 41.9% for Mansa, 52.8% for MMS and 54.4% for Sahara, with the lowest WER for [31?] speakers and the lowest CER for [30?] (exact binomial tests against a chance rate of 1/4, both p < 0.001). Because STT WER on human speech is similar across systems, this gap likely reflects the intelligibility of each synthetic voice, although each system’s STT may also recognise its own synthetic speech differently; transcribing all four systems’ TTS output with one shared recogniser would separate the two. Output duration does not explain the ranking: Khaya and MMS had nearly identical median duration ratios (0.79 and 0.77) yet ranked first and third, and Sahara, ranked last, produced the longest audio (median ratio 1.39). MMS lost over half the reference words in 31 clips, mostly from English-heavy speakers (P-006, P-007, P-009; WER up to 87.4%), possibly because its Shona voice gives English words a Shona pronunciation the recogniser cannot recover. Mansa and Khaya did so in only two clips and one, respectively. No system hallucinated, and the ranking (Khaya, Mansa, MMS, Sahara) held across all profiles.

**Table 3.** Text-to-speech loopback results (965 clips, 31 speakers)

| System | WER (%) | CER (%) | Seg. loss (clips) | Median synthesis (s) |
|---|---|---|---|---|
| Mansa | 41.9 | 11.8 | 2 | 14.23 |
| MMS | 52.8 | 14.6 | 31 | 0.25† |
| Sahara | 54.4 | 28.0 | 46 | 20.13‡ |
| Khaya | 30.8 | 8.9 | 1 | 28.42* |

†, \* As in Table 2. ‡Median of the 916 clips with a recorded time. It includes queueing in Sahara's asynchronous TTS service (up to 776 s). The other 49 clips were retrieved from earlier timed-out jobs and have no time recorded.

## IV. Discussion

### A. Implications for deployment

Overall WER hides how single-language pipelines struggle with code-switching. With the language fixed to Shona, English-dominant speakers have the highest STT CER for every system, and Sahara’s WER reaches 72.9–85.1% on English-heavy speakers. Without adaptation, at 53.4–54.5% WER, no system is reliable for Shona–English patient queries. WER may also overstate errors in Shona, whose conjunctive orthography makes one wrong affix a whole-word error; human annotators differ by 23.1% WER but only 7.1% CER. We therefore also report CER.

Operational reliability reflects temporary service problems, not model capability: MMS, run locally, completed all 965 clips on the first run, whereas Mansa, Sahara and Khaya needed reruns after credit limits and server errors.

Deployment also depends on cost, licensing and data governance. Mansa, Sahara, and Khaya are paid hosted APIs that send patient audio outside the organisation, and MMS weights are licensed for non-commercial use only (CC BY-NC 4.0), hence the need for open source alternatives at scale.

### B. Limitations

Limitations include undercounted code-mixing, because CMI counts [SHR] spans as Shona; uneven [SHR] coverage, low agreement on [SHR] (κ = 0.20) and medical-term tags (κ = 0.27); non-standard spelling of Shona-ised English; self-reported speaker profiles; and agreement measured on only 100 clips ((10.4% of total dataset).

For evaluation, STT used a fixed Shona setting. TTS loopback relied on each system’s own recogniser and synthesised patient queries rather than assistant answers, and latencies compare a local GPU with hosted APIs.

## v. Conclusions

With STT WER of 53–55%, current systems are far from handling code-switched patient speech, and TTS loopback WER of 30.8–52.8% suggests that a single-language voice degrades on English-heavy text, although loopback cannot fully separate synthesis errors from recognition errors.

As the first release in a planned multilingual series, v1 sets the design for later versions covering Zambezi languages. Future work will fine-tune openly licensed, self-hostable STT and TTS models on a separately collected Shona–English dataset, harmonize annotations across the dataset, retaining Zambezi ECHO v1 as a held-out benchmark. Zambezi ECHO v1 is available under a CC BY-SA 4.0 licence, which permits commercial use, through gated access on Hugging Face [19].

## Data Availability

All data produced are available at https://huggingface.co/dawahealth under a CC BY-SA 4.0

https://huggingface.co/datasets/dawahealth/Zambezi_ECHO_v1

## Compliance with ethical requirements

### Ethics approval

Formal ethics approval was not sought because adult volunteers (aged 19–47) voiced role-play health scenarios with no true clinical records. All speakers gave written informed consent covering recording, transcription, identification by participant code only, the right to skip prompts or withdraw, and use of de-identified responses for AI benchmarking, publication and model development. The dataset is released under gated access. Users agree not to identify or contact speakers, use recordings for voice cloning, and to delete any withdrawn recordings.

### Annotator biases

All transcriptions were produced by the authors, tertiary-educated bilingual Shona–English speakers, one with medical training. This supports accurate transcription of medical terms, but annotators fluent in English and clinical vocabulary may tag English and medical spans differently from less English-dominant listeners, and Shona-ised English spellings follow their own conventions. Annotator demographics are released with the benchmark.

### Language representation

Focusing on Shona–English code-switching from three regional accents leaves out Zimbabwe’s other dialects and language communities; the 2013 Constitution recognises 16 official languages, including Ndebele, the second most widely spoken.

### Use of AI tools

Jenni AI was used to find and insert citations, and Claude (Anthropic) was used to flag possible annotation errors, omissions, and to assist with final language editing. ElevenLabs assisted with inter-annotator agreements.

The authors verified all content and take full responsibility for the final text.

